# Divergent trends in HIV drug resistance after the national transition to dolutegravir in Tanzania: two population-based surveys of virologically unsuppressed adults, 2016–2017 and 2022–2023

**DOI:** 10.64898/2026.12.19.26370971

**Authors:** Prosper F Njau, Furahini Mbise, Doreen Kamori, Peter Richard Torokaa, Lawrence Amon Mapunda, Sylivester Asimwe Muhigi, Johnson Mshiu, Calvin Andrea, Joan Rugemalila, Henerico Shimba, Charles Kafaiya, Jeremia Sebastian, Baraka Pallangyo, Esther Ngadaya, Candida Moshiro, Sayoki Mfinanga, Muhammad Bakari, Wafaie Fawzi, Christopher Sudfeld, Grace Magembe, Bruno F Sunguya

## Abstract

Tanzania replaced efavirenz- and nevirapine-based first-line antiretroviral therapy with tenofovir, lamivudine and dolutegravir in 2019, and viral load suppression among adults on treatment subsequently rose from 87.0% to 94.3%. Whether this gain changed population-level HIV drug resistance has not been reported. We compared the two nationally representative Tanzania HIV Impact Surveys, conducted in 2016–2017 and 2022–2023, analysing 254 and 277 adults aged 15 years and older who had HIV RNA of at least 1,000 copies/mL and a successful genotype. Prevalence was weighted to the national population with variance from jackknife replicate weights, and change was estimated by survey-weighted logistic regression adjusted for sex and age within three strata: recent infection, long-term infection on treatment, and long-term infection not on treatment.

Resistance moved in opposite directions in the two strata that matter most for programmes. Among adults on treatment, resistance to non-nucleoside reverse transcriptase inhibitors fell from 72.7% to 31.1% (aOR 0.20, 95%CI 0.07 to 0.53) and resistance to nucleoside analogues from 51.3% to 11.2% (0.10, 0.03 to 0.34). Among adults not on treatment it rose, from 12.7% to 22.0% (2.44, 1.24 to 4.77). These opposing changes cancelled, leaving resistance unchanged overall (22.5% against 23.2%), an apparent stability that conceals the shift beneath it. Resistance to the anchor drug detected in blood fell from 86.7% to 5.1%, and resistance-associated viremia from 9.4 to 1.8 per 100 adults on treatment, a reduction of 81%. Integrase inhibitor resistance, measured in 2022–2023 only, was 9.9% for any mutation and 4.8% for non-polymorphic mutations.

Viral suppression improved without the accumulation of resistance seen under the older regimens. Resistance is now concentrated among people who are not on treatment, so closing the diagnosis and treatment gap, and adding integrase genotyping to routine resistance surveillance, are the priorities.

## Introduction

HIV drug resistance threatens the durability of antiretroviral therapy (ART) programmes, and WHO surveillance has documented rising resistance first to non-nucleoside reverse transcriptase inhibitors (NNRTIs) and, more recently, to dolutegravir [1]. Rising NNRTI resistance prompted the 2019 WHO recommendation of dolutegravir, an integrase strand transfer inhibitor (INSTI) with a high genetic barrier to resistance, as the preferred first- and second-line anchor drug [2,3], and dolutegravir-based regimens have since replaced NNRTI-based first-line ART across sub-Saharan Africa. Eastern and Southern Africa is home to more than half of the 41.0 million people living with HIV worldwide [4], so the durability of first-line treatment in the region determines whether global treatment gains are sustained.

In Tanzania, treatment outcomes improved substantially between the two most recent nationally representative Tanzania HIV Impact Surveys (THIS), conducted in 2016–2017 and 2022–2023 [5,6]. We previously reported that awareness of HIV-positive status rose from 61.0% to 83.0%, ART coverage among those aware from 93.6% to 97.9%, and viral load suppression (VLS) among adults on ART, the third 95, from 87.0% to 94.3% [7]. Over the same period the population prevalence of detectable HIV viremia declined by 41%, whereas HIV incidence remained stable, suggesting that the decline was driven by treatment rather than by fewer new infections [8].

The transition would be expected to reduce acquired NNRTI resistance among people living with HIV (PLHIV) on treatment, but not to remove NNRTI resistance already circulating among untreated or newly infected people, and it introduces a risk of resistance to INSTIs. Facility-based surveys in Tanzania have documented INSTI mutations among PLHIV with viremia on ART [9–11], and a population-based cohort in Uganda showed pre-treatment NNRTI resistance continuing to rise even as overall population resistance declined during ART scale-up [12].

To our knowledge, no study has compared nationally representative drug resistance data from Tanzania before and after the introduction of dolutegravir. We aimed to compare the prevalence of HIV drug resistance among virologically unsuppressed adults between the two surveys, overall and within strata defined by infection recency and ART status, to assess resistance to the regimen actually received, and to describe INSTI resistance in 2022–2023.

## Materials and methods

### Study design and data sources

This was a secondary analysis of two nationally representative, household-based, cross-sectional surveys: THIS 2016–2017 (October 2016 to August 2017) and THIS 2022–2023 (November 2022 to March 2023) [5,6]. Both used stratified two-stage cluster sampling across all regions of Tanzania Mainland and Zanzibar, home-based HIV testing, and laboratory confirmation of HIV status, viral load (VL), LAg-avidity recency testing and antiretroviral (ARV) drug detection. For each survey, the drug resistance dataset was linked to the adult biomarker and adult interview datasets by participant identifier [5,6,13].

The THIS 2016–2017 and THIS 2022–2023 datasets were accessed for research purposes on 1 September 2026. The authors accessed only de-identified datasets and had no access to participant names, contact details or any other direct identifiers, either during or after the analysis.

### Ethics statement

Both rounds were approved by the institutional review boards of the U.S. Centers for Disease Control and Prevention (7423), Columbia University Medical Center (AAAU2766 M01Y01), the Tanzania National Institute for Medical Research (NIMR/HQ/R.8a/Vol.1X/4125) and the Zanzibar Health Research Institute (ZAHREC/04/PR/SEPT/2022/29). In both parent surveys, informed consent was given verbally, participants aged 15 to 17 years gave verbal assent after a parent or guardian had given verbal permission, except for emancipated minors, who consented on their own behalf [5,6]. The present analysis used de-identified data only and required no additional consent.

### Selection for drug resistance testing

THIS 2016–2017 was designed primarily to characterise transmitted drug resistance. All adults whose infection was classified as recent and whose VL was ≥1,000 copies/mL were genotyped, whereas adults with long-term infection were sub-sampled at approximately ten per region. THIS 2022–2023 was designed to describe resistance among all virologically unsuppressed adults, and all adults with a VL ≥1,000 copies/mL were genotyped for both the PR/RT and the integrase region. Children tested in either round were excluded.

### Laboratory methods

In 2016–2017, plasma or dried blood spot specimens were processed at the Tanzania national reference laboratory using Qiagen extraction and the Applied Biosystems HIV-1 Genotyping Kit, which amplifies a 1.3 kb PR/RT fragment of the pol gene [13]; integrase was not sequenced. In 2022–2023, plasma RNA was extracted using QIAamp, PureLink or MagMAX kits, and the PR, RT and integrase regions were amplified with the HIV-1 genotyping kit with integrase (ThermoFisher Scientific). Sequences were assembled with RECall, checked for quality and cross-contamination, and interpreted with the Stanford HIVdb algorithm [14,15]; the 2022–2023 sequences were additionally checked with the WHO HIVDR quality control tool [16]. The assay threshold was 1,000 copies/mL in both rounds.

### Definitions

Drug class resistance was defined as the presence of at least one mutation of that class on the survey’s mutation panel. INSTI resistance was defined as any INSTI mutation in the 2022–2023 dataset, reported on two bases: any mutation, and non-polymorphic mutations only, excluding T97A, E157Q and L74M/I. Recent infection was classified by the PHIA recent infection testing algorithm, which combines LAg-avidity, viral load and ARV detection; because detectable ARVs exclude a participant from that classification, a recent infection was counted as on ART only where drug was detected in blood. On ART was defined as self-reported current ART use or ARVs detected in blood, applying the THIS 2022–2023 definition to both rounds. Participants were grouped into three comparison strata: recent infection, long-term infection on ART, and long-term infection not on ART.

### Statistical analysis

Drug resistance weights for unsuppressed adults were released with THIS 2022–2023, derived from the blood-test weight and adjusted for drug resistance testing within weighting classes [5]. Equivalent weights were not released for THIS 2016–2017 and were therefore constructed from the documented selection algorithm, so that both rounds represent the same population. The blood-test weight was divided by the probability of selection, 1 for recent infections and the regional proportion of eligible long-term infections genotyped, and adjusted for genotyping failure within recency and ART strata. Both adjustments were applied to all 257 replicate weights (S1 Table).

Estimates were survey-weighted; unweighted results are reported in the supporting information (S2 Table). Variance was estimated from jackknife replicate weights (277 official for 2022–2023; 257 reconstructed for 2016–2017), with Korn–Graubard confidence intervals (CIs) for prevalence. Between-survey change in NNRTI, NRTI and any PR/RT resistance was estimated as an adjusted odds ratio (aOR) by survey-weighted logistic regression adjusted for sex and age, fitted within stratum and overall with stratum as a covariate; a Wald test of the survey-by-stratum interaction assessed heterogeneity of change. Estimates from fewer than 25 participants are reported without CIs. INSTI resistance was estimated among integrase-sequenced adults using the integrase weights.

As some decline in NNRTI resistance was anticipated following NNRTI withdrawal, resistance to the anchor drug class and to the NRTI backbone was additionally compared among adults on ART with the anchor drug detected in blood, using exact binomial CIs and denominators restricted to adults with a successful sequence for the relevant gene region. Adherence was added to the regression for adults on ART. Sensitivity and secondary analyses are described in the supporting information (S1 Text and S3 Table). Analyses used R 4.3 (survey package). The study is reported in accordance with the STROBE guideline for cross-sectional studies.

## Results

### Study population

Of 1,895 HIV-positive adults in THIS 2016–2017, 900 had a VL ≥1,000 copies/mL. Of these, 270 were genotyped, comprising all 33 recent infections and 237 of the 833 adults with long-term infection; the remaining 34 could not be classified by recency and were not eligible for either sampling frame. Of the 270 genotyped, 254 (94.1%) produced a PR/RT sequence. In THIS 2022–2023, all 350 of the 1,850 HIV-positive adults with a VL ≥1,000 copies/mL were genotyped, producing PR/RT sequences in 277 (79.1%) and integrase sequences in 291 (83.1%). Participant flow for each round is shown in Fig 1.

**Fig 1.**
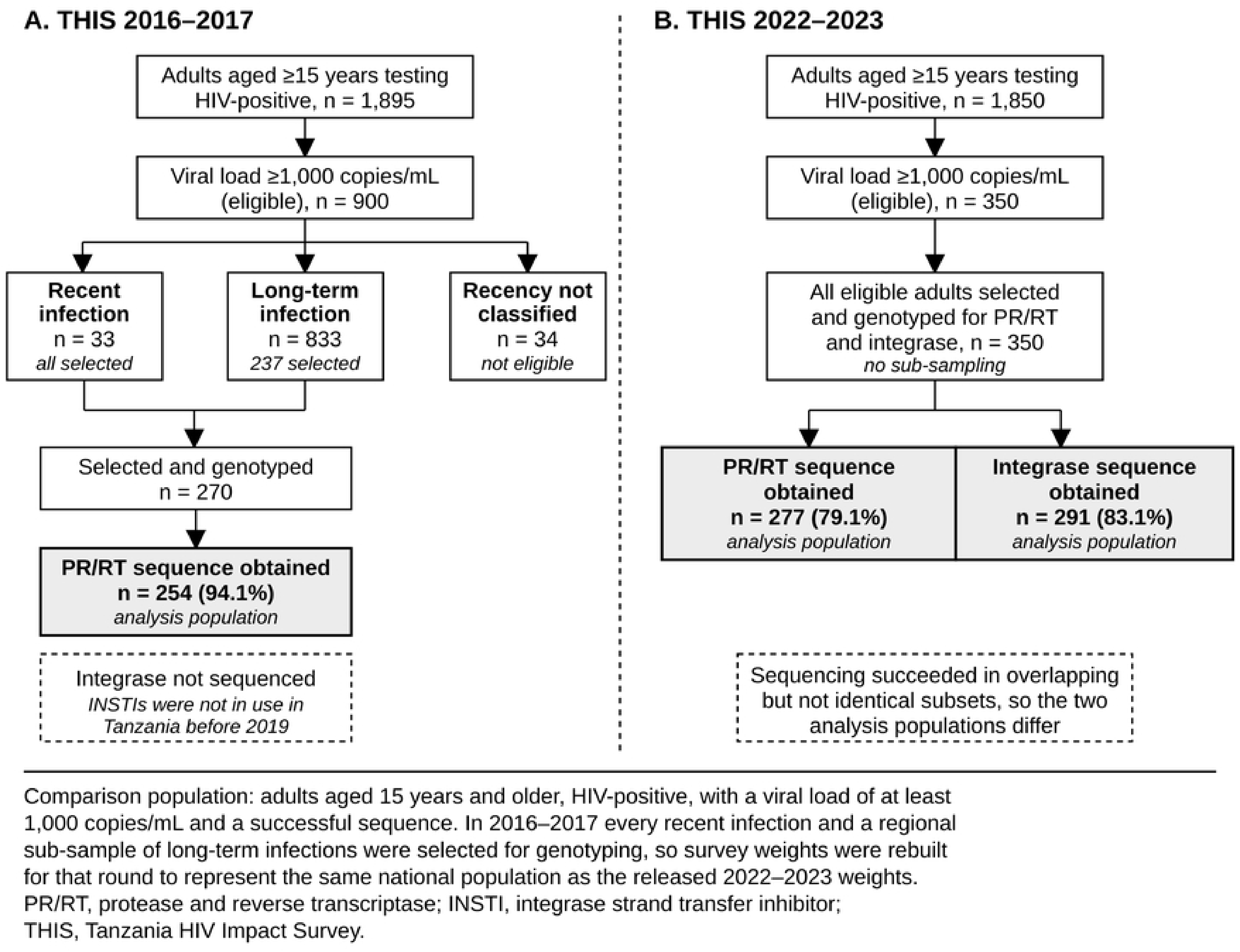
Participant flow, Tanzania HIV Impact Surveys 2016–2017 and 2022–2023. In 2016–2017, all recent infections and a regional sub-sample of long-term infections were selected for genotyping; in 2022–2023, all adults with a viral load ≥1,000 copies/mL were selected. PR/RT and integrase sequencing succeeded in different individuals in 2022–2023, so the two analysis populations differ.

The analysis population comprised 254 adults from 2016–2017 and 277 from 2022–2023 (Table 1). The distributions of sex, age group, residence type and HIV subtype did not differ significantly between the surveys. Recent infections accounted for a larger proportion of the 2016–2017 sample (12.2% vs 6.9%, p=0.038), reflecting that survey’s selection design, and the proportion on ART was higher in 2022–2023 (22.0% vs 15.4%).

**Table 1.** Characteristics of genotyped adults with HIV RNA ≥1,000 copies/mL, THIS 2016–2017 and THIS 2022–2023. n (%), unweighted; p from Fisher’s exact test.

| **Characteristic** | **2016–2017 (N=254)** | **2022–2023 (N=277)** | **p** |
|---|---|---|---|
| **Sex** |  |  | 0.362 |
| Male | 83 (32.7) | 102 (36.8) |  |
| Female | 171 (67.3) | 175 (63.2) |  |
| **Age, years** |  |  | 0.435 |
| 15–24 | 34 (13.4) | 40 (14.4) |  |
| 25–34 | 82 (32.3) | 72 (26.0) |  |
| 35–49 | 93 (36.6) | 107 (38.6) |  |
| 50+ | 45 (17.7) | 58 (20.9) |  |
| **Residence** |  |  | 0.278 |
| Urban | 85 (33.5) | 106 (38.3) |  |
| Rural | 169 (66.5) | 171 (61.7) |  |
| **Wealth quintile** |  |  | 0.058 |
| Lowest | 61 (24.0) | 69 (24.9) |  |
| Second | 47 (18.5) | 58 (20.9) |  |
| Middle | 66 (26.0) | 48 (17.3) |  |
| Fourth | 51 (20.1) | 52 (18.8) |  |
| Highest | 29 (11.4) | 50 (18.1) |  |
| **Education** |  |  | 0.098 |
| No education | 60 (23.6) | 48 (17.3) |  |
| Primary | 164 (64.6) | 180 (65.0) |  |
| Secondary | 29 (11.4) | 45 (16.2) |  |
| More than secondary | 1 (0.4) | 4 (1.4) |  |
| **Marital status** |  |  | 0.066 |
| Never married | 29 (11.4) | 52 (18.8) |  |
| Married/cohabiting | 136 (53.5) | 146 (52.7) |  |
| Divorced/separated | 56 (22.0) | 45 (16.2) |  |
| Widowed | 33 (13.0) | 34 (12.3) |  |
| **Infection recency** |  |  | 0.038 |
| Long-term | 223 (87.8) | 258 (93.1) |  |
| Recent | 31 (12.2) | 19 (6.9) |  |
| **ART status** |  |  | 0.002 |
| Currently on ART | 39 (15.4) | 61 (22.0) |  |
| Initiated ART previously but not currently on treatment | 0 (0.0) | 7 (2.5) |  |
| ART-naïve | 215 (84.6) | 209 (75.5) |  |
| **HIV-1 subtype** |  |  | 0.387 |
| A | 95 (37.4) | 96 (34.7) |  |
| C | 101 (39.8) | 122 (44.0) |  |
| D | 26 (10.2) | 18 (6.5) |  |
| Recombinant/CRF | 28 (11.0) | 33 (11.9) |  |
| Other | 4 (1.6) | 8 (2.9) |  |

The ARVs detected in blood were consistent with the national regimen change. In 2016–2017, 34 of the 270 genotyped adults had detectable ARVs, comprising efavirenz in 23 and nevirapine in 11; in 2022–2023, 56 of 350 had detectable ARVs, of whom 53 (94.6%) had dolutegravir. Self-reported ART use and ARV detection frequently identified different individuals, and mismatch was more common in 2022–2023 (Table 1).

### Change in drug resistance between the surveys

Overall, drug resistance among unsuppressed adults did not differ significantly between the surveys. Weighted NNRTI resistance was 22.5% in 2016–2017 and 23.2% in 2022–2023 (aOR 0.98 [95% CI: 0.56–1.74]), NRTI resistance 9.9% and 6.8%, and any PR/RT resistance 25.4% and 27.6% (Tables 2 and 3). This apparent stability did not hold once participants were stratified by recency and ART status: it was the net result of strata moving in opposite directions, and the magnitude of change differed significantly between them (p<0.001 for NNRTI, p=0.002 for NRTI). All estimates in this section refer to adults who were unsuppressed and successfully genotyped, not to all PLHIV in the stratum named.

**Table 2.** Weighted prevalence of drug resistance among unsuppressed adults, THIS 2016–2017 (rebuilt weights) and THIS 2022–2023. % [95% CI], Korn–Graubard intervals with variance from jackknife replicate weights.

| **Group** | **Class** | **2016–2017** | **2022–2023** |
|---|---|---|---|
| All | NNRTI | 22.5 [17.0–28.8] | 23.2 [16.7–30.7] |
| All | NRTI | 9.9 [6.1–14.9] | 6.8 [3.9–10.9] |
| All | PI | 2.1 [0.8–4.6] | 2.7 [1.1–5.4] |
| All | Any PR/RT | 25.4 [19.6–32.1] | 27.6 [21.2–34.8] |
| All | INSTI | Not measured† | 9.9 [6.2–14.8] |
| All | INSTI, non-polymorphic | Not measured† | 4.8 [2.3–8.8] |
| Recent infection§ | NNRTI | 22.7 [7.1–47.1] | 14.8§ |
| Recent infection§ | Any PR/RT | 27.1 [9.8–51.6] | 16.6§ |
| Long-term, on ART | NNRTI | 72.7 [54.4–86.6] | 31.1 [18.2–46.6] |
| Long-term, on ART | NRTI | 51.3 [30.6–71.7] | 11.2 [3.2–26.3] |
| Long-term, on ART | INSTI | Not measured† | 9.4 [3.5–19.5] |
| Long-term, on ART | INSTI, non-polymorphic | Not measured† | 4.6 [0.7–14.7] |
| Long-term, not on ART | NNRTI | 12.7 [7.6–19.4] | 22.0 [14.3–31.4] |
| Long-term, not on ART | NRTI | 2.0 [0.5–5.4] | 5.7 [2.8–10.1] |
| Long-term, not on ART | INSTI | Not measured† | 9.7 [5.5–15.7] |
| Long-term, not on ART | INSTI, non-polymorphic | Not measured† | 4.1 [1.6–8.7] |

†INSTIs were not in use and integrase was not sequenced in 2016–2017. Non-polymorphic INSTI rows exclude T97A, E157Q and L74M/I, which are common natural variants in non-B subtypes and confer no resistance alone. §Too few people in 2022–2023 (n=19) for reliable intervals; point estimate only.

**Table 3.** Change in resistance between surveys: survey-weighted odds ratio for 2022–2023 vs 2016– 2017, adjusted for sex and age group.

| **Group** | **Class** | **Weighted aOR for 2022-2023 as compared to 2016-2017 [95% CI]** |
|---|---|---|
| Long-term, on ART | NNRTI | 0.20 [0.07–0.53] |
| Long-term, on ART | NRTI | 0.10 [0.03–0.34] |
| Long-term, on ART | Any PR/RT | 0.27 [0.10–0.73] |
| Long-term, not on ART | NNRTI | 2.44 [1.24–4.77] |
| Long-term, not on ART | NRTI | 2.66 [0.74–9.61] |
| Long-term, not on ART | Any PR/RT | 2.18 [1.19–3.98] |
| Recent infection | NNRTI | 0.67 [0.07–6.26] |
| Recent infection | Any PR/RT | 0.64 [0.08–4.97] |
| All, adjusted for group | NNRTI | 0.98 [0.56–1.74] |
| All, adjusted for group | NRTI | 0.53 [0.23–1.21] |
| All, adjusted for group | Any PR/RT | 1.08 [0.65–1.79] |

Test that change differs between groups (weighted): p<0.001 for NNRTI, p=0.002 for NRTI, p<0.001 for any PR/RT. Variance from jackknife replicate weights.

Among adults with long-term infection on ART, resistance declined substantially. NNRTI resistance decreased from 72.7% to 31.1% (aOR 0.20 [95% CI: 0.07–0.53]) and NRTI resistance from 51.3% to 11.2% (aOR 0.10 [95% CI: 0.03–0.34]). Dual NNRTI and NRTI resistance, present in more than half of this stratum in 2016–2017, was observed in 6.6% in 2022–2023.

Among adults with long-term infection who were not on ART, resistance increased. NNRTI resistance rose from 12.7% to 22.0% (aOR 2.44 [95% CI: 1.24–4.77], p=0.009) and any PR/RT resistance from 16.1% to 26.2% (aOR 2.18 [95% CI: 1.19–3.98]). NRTI resistance also increased, from 2.0% to 5.7%, although not significantly. In the unweighted analysis the increase in NNRTI resistance was in the same direction but did not reach significance (aOR 1.78 [95% CI: 0.99–3.19]), so this finding rests on the weighted analysis. The increase persisted when common polymorphic NNRTI mutations were excluded (aOR 2.02 [95% CI: 0.89–4.60]), and K103N increased from 4.9% to 8.6% while M184V remained rare.

Among adults with recent infection, NNRTI resistance was 22.7% in 2016–2017 and 14.8% in 2022–2023 (aOR 0.67 [95% CI: 0.07–6.26]); with 31 and 19 participants these estimates are imprecise. PI resistance remained uncommon throughout (2.1% and 2.7%). The unweighted comparison showed the same pattern in both directions, and restricting both surveys to the mutations tested in both rounds did not alter the NNRTI findings (S4 Table).

### Resistance to the regimen in use

Among genotyped unsuppressed adults who reported current ART use, ARVs were detected in blood in 79% (30/38) in 2016–2017 and 61% (37/61) in 2022–2023 (Table 4). Among those with ARVs detected, NNRTI resistance declined from 86.7% (26/30) to 27.0% (10/37) (aOR 0.08 [95% CI: 0.03–0.27]) and NRTI resistance from 70.0% to 10.8% (aOR 0.09 [95% CI: 0.02–0.40]).

**Table 4.** Resistance among adults with long-term infection on ART, by antiretroviral drug detected in blood, THIS 2016–2017 and 2022–2023.

| **Survey** | **Drug detected in blood** | **N** | **NNRTI resistance** | **NRTI resistance** | **INSTI resistance** |
|---|---|---|---|---|---|
| 2016–2017 | Efavirenz or nevirapine | 30 | 26/30 (86.7) | 21/30 (70.0) | Not measured |
| 2016–2017 | None (self-report only) | 8 | 3/8 (37.5) | 1/8 (12.5) | Not measured |
| 2022–2023 | Dolutegravir | 35 | 8/35 (22.9) | 2/35 (5.7) | 2/30 (6.7) |
| 2022–2023 | Efavirenz or protease inhibitor | 2 | 2/2 | 2/2 | 0/2 |
| 2022–2023 | None (self-report only) | 24 | 7/24 (29.2) | 1/24 (4.2) | 3/23 (13.0) |

Data are n/N (%), unweighted, and describe genotyped participants rather than the population. n is the number with a PR/RT sequence, the denominator for the NNRTI and NRTI columns; INSTI cells show their own denominator. Among adults with any ARV detected, 2022–2023 vs 2016–2017 (adjusted for sex and age): NNRTI aOR 0.08 [95% CI: 0.03–0.27] weighted, 0.07 [95% CI: 0.02–0.26] unweighted; NRTI aOR 0.09 [95% CI: 0.02–0.40] weighted, 0.05 [95% CI: 0.01–0.20] unweighted.

Assessed against the regimen actually in use, the change was larger still (Table 5). In 2016–2017, among the 30 adults with efavirenz or nevirapine detected, 26 had NNRTI resistance (86.7%) and 21 had NRTI resistance (70.0%). In 2022–2023, among adults with dolutegravir detected, 2 of the 39 with an integrase sequence had INSTI resistance (5.1%), 2 of the 35 with a PR/RT sequence had NRTI resistance (5.7%), and 4 of the 30 with both sequences had either (13.3%). The three denominators differ because integrase and PR/RT sequencing succeeded in overlapping but not identical subsets.

**Table 5.** Resistance to the regimen in use, and estimated number of adults carrying resistance, THIS 2016–2017 and 2022–2023.

| **Measure** | **2016–2017** | **2022–2023** |
|---|---|---|
| **A. Adults on ART with unsuppressed viral load and anchor drug in blood** | Efavirenz or nevirapine | Dolutegravir |
| Resistance to anchor drug class, n/N (%) [95% CI] | 26/30 (86.7) [69.3–96.2] | 2/39 (5.1) [0.6–17.3] |
| NRTI resistance | 21/30 (70.0) [50.6–85.3] | 2/35 (5.7) [0.7–19.2] |
| Anchor class or NRTI resistance | 26/30 (86.7) [69.3–96.2] | 4/30 (13.3) [3.8–30.7] |
| **B. Estimated number of adults [95% CI]** |  |  |
| Unsuppressed adults, all | 729,000 [629,000–829,000] | 340,000 [301,000–379,000] |
| With NNRTI resistance | 164,000 [121,000–207,000] | 79,000 [54,000–103,000] |
| With NRTI resistance | 72,000 [42,000–103,000] | 23,000 [12,000–35,000] |
| With any PR/RT resistance | 185,000 [138,000–232,000] | 94,000 [69,000–119,000] |
| With non-polymorphic INSTI mutation | Not measured‡ | 16,000 [6,000–27,000] |
| With major dolutegravir mutation | Not measured‡ | 2,000 [0–5,000]§ |
| Long-term on ART: unsuppressed | 115,000 [78,000–151,000] | 61,000 [41,000–81,000] |
| Long-term on ART: with NNRTI resistance | 83,000 [53,000–114,000] | 19,000 [8,000–30,000] |
| Long-term not on ART: unsuppressed | 588,000 [493,000–684,000] | 258,000 [223,000–293,000] |
| Long-term not on ART: with NNRTI resistance | 75,000 [41,000–108,000] | 57,000 [34,000–79,000] |
| Recent infection: unsuppressed | 26,000 [16,000–36,000] | 21,000 [10,000–32,000] |

Panel A: unweighted, exact binomial CIs. Denominators differ by row because each is restricted to adults with a successful sequence for the gene region concerned: of 53 adults with dolutegravir detected in blood in 2022–2023, 39 had an integrase sequence (anchor class), 35 a PR/RT sequence (NRTI backbone) and 30 both (anchor class or NRTI). The two adults with integrase resistance are the same individuals in every row. Panel B: weighted totals with replicate-weight CIs, rounded to the nearest thousand; long-term not on ART includes adults with unknown ART status. ‡Integrase was not sequenced in 2016–2017. INSTI rows use the integrase-sequenced subsample (291 adults) and its own survey weights, which sum to the same national frame (340,059 adults) as the PR/RT weights. Non-polymorphic excludes T97A, E157Q and L74M/I, which are common in non-B subtypes and confer no resistance alone. Estimates for any INSTI mutation, and all INSTI estimates by stratum, are in S5 and S6 Tables. §Rests on a single participant, one recent infection carrying both R263K and N155H. The 39 adults here are those with dolutegravir detected and an integrase sequence, and are unrelated to the 39 adults on ART in 2016–2017 shown in Table 1.

### Adherence among adults on ART

Reported adherence was similar in the two rounds (Fisher p=0.64), and most adults on ART who had viremia reported missing no days of treatment (Table 6). Adjusting for self-reported adherence did not attenuate the decline in resistance among adults on ART (NNRTI aOR 0.17 [95% CI: 0.06–0.48]; NRTI aOR 0.05 [95% CI: 0.01–0.23]).

**Table 6.** Adults with long-term infection on ART, by self-reported adherence. n/N (%), unweighted: sub-groups are too small for population estimates and are shown as counts.

| **Survey** | **Self-reported adherence** | **N** | **ARVs detected** | **NNRTI** | **NRTI** | **Any PR/RT** | **INSTI** | **No resistance of any class tested** |
|---|---|---|---|---|---|---|---|---|
| 2016–2017 | Missed no days | 24 | 18/24 (75.0) | 18/24 (75.0) | 15/24 (62.5) | 18/24 (75.0) | Not tested | 6/24 (25.0) |
| 2016–2017 | Missed ≥1 day | 4 | 2/4 | 4/4 | 3/4 | 4/4 | Not tested | 0/4 |
| 2016–2017 | Not reported | 10 | 10/10 (100.0) | 7/10 (70.0) | 4/10 (40.0) | 7/10 (70.0) | Not tested | 3/10 (30.0) |
| 2022–2023 | Missed no days | 32 | 13/32 (40.6) | 9/32 (28.1) | 1/32 (3.1) | 12/32 (37.5) | 4/31 (12.9) | 16/32 (50.0) |
| 2022–2023 | Missed ≥1 day | 9 | 4/9 | 5/9 | 4/9 | 5/9 | 0/7 | 4/9 |
| 2022–2023 | Not reported | 20 | 20/20 (100.0) | 3/20 (15.0) | 0/20 (0.0) | 4/20 (20.0) | 1/16 (6.2) | 15/20 (75.0) |

Change between rounds among adults on ART (2022–2023 vs 2016–2017, adjusted for sex and age), before and after adding adherence to the model: NNRTI aOR 0.20 [95% CI: 0.07–0.53] and 0.17 [95% CI: 0.06–0.48] weighted, 0.15 [95% CI: 0.06–0.39] and 0.13 [95% CI: 0.05–0.36] unweighted; NRTI aOR 0.10 [95% CI: 0.03–0.34] and 0.05 [95% CI: 0.01–0.23] weighted, 0.06 [95% CI: 0.02–0.21] and 0.03 [95% CI: 0.01–0.16] unweighted. “Not reported” means the adherence question was not asked because the participant did not report taking ART; percentages are shown only where the denominator reaches 10.

Among adults who reported missing no days, whose virus was unsuppressed despite reported full adherence, the rounds differed markedly. In 2016–2017, 18 of 24 (75.0%) carried NNRTI resistance and 18 of 24 had ARVs detected, with only 6 of 24 (25.0%) free of resistance to any class tested. In 2022–2023, 9 of 32 (28.1%) carried NNRTI resistance, 16 of 32 (50.0%) had no resistance of any class tested, and 13 of 32 (40.6%) had ARVs detected. Because self-reported adherence is known to be over-reported, these figures are interpreted alongside drug detection.

### Resistance-associated viremia per 100 adults on ART

Combining our estimates with the published third 95 for the same surveys [7], the number of adults on ART who were unsuppressed declined from 13.0 [95% CI: 10.5–15.9] to 5.7 [95% CI: 4.4–7.4] per 100, a reduction of 56% [95% CI: 39–69]. Those carrying NNRTI-resistant virus declined further, from 9.4 to 1.8 per 100, a reduction of 81% [95% CI: 67–91], and those carrying NRTI-resistant virus from 6.7 to 0.6 per 100 (Table 7). In absolute terms, the estimated number of unsuppressed adults declined from 729,000 to 340,000, and the number carrying NNRTI resistance from 164,000 to 79,000 (Table 5).

**Table 7.** Resistance-associated viremia per 100 adults on ART, combining the published third 95 [7] with weighted resistance prevalence from this analysis.

|  | **2016–2017, per 100 on ART** | **2022–2023, per 100 on ART** | **Relative reduction** |
|---|---|---|---|
| Unsuppressed (third 95) [7] | 13.0 [10.5–15.9] | 5.7 [4.4–7.4] | 56% [39–69] |
| With NNRTI resistance | 9.4 [6.7–12.5] | 1.8 [0.9–2.8] | 81% [67–91] |
| With NRTI resistance | 6.7 [3.8–9.8] | 0.6 [0.0–1.4] | 90% [75–100] |
| With any PR/RT resistance | 9.5 [6.7–12.5] | 2.1 [1.2–3.2] | 77% [61–88] |

Monte Carlo combination of two estimates, each drawn from a normal distribution matched to its confidence interval; intervals carry the uncertainty of both. Approximate: the third 95 counts adults on ART by self-report adjusted for ARV detection, while our stratum also includes adults with ARVs detected who did not report treatment and excludes recent infections.

### Mutation patterns and INSTI resistance

Among adults on ART, the 2016–2017 mutation profile was typical of failing NNRTI-based therapy, comprising K103N in 19 of 38, M184V in 21, thymidine analogue mutations in 15 and K65R in 4. In 2022–2023, these declined to K103N in 4 of 61, M184V in 5, thymidine analogue mutations in 2 and K65R in none. Among long-term untreated adults, K103N increased from 4.9% to 8.6%, and E138A, a polymorphic NNRTI mutation, was the second most frequent NNRTI mutation in both surveys (5.5% and 7.2%).

Integrase was sequenced in 2022–2023 only, so these results describe the current situation rather than change over time. INSTI mutations were found in 26 of 291 adults, a weighted prevalence of 9.9% [95% CI: 6.2–14.8]; restricted to non-polymorphic mutations, 11 of 291 and 4.8% [95% CI: 2.3–8.8]. Any mutation was similar among adults on ART (9.4%) and long-term untreated adults (9.7%), and was observed in 2 of 19 recent infections (Table 2). Most mutations were accessory, comprising L74M and T97A (7 each), E157Q (5), and D232N and L74I (3 each; S5 and S6 Tables). The only two major dolutegravir mutations, R263K and N155H, were carried by the same recently infected adult, in whom no ARVs were detected in blood.

## Discussion

The transition to dolutegravir-based first-line ART has been adopted across sub-Saharan Africa, but its consequences for population-level HIV drug resistance remain unknown, because WHO surveillance has tracked resistance largely through facility- and laboratory-based rather than population-based surveys [1,17]. Among adults failing ART, NNRTI resistance declined from almost three quarters to under a third, and NRTI resistance from approximately half to about one in ten, whereas among untreated adults with long-term infection it increased, from about one in eight to more than one in five.

Our prior analyses found that the third 95 rose from 87.0% to 94.3% and suggested that a well-tolerated one-tablet dolutegravir regimen had contributed [7]. These data provide the first national test of that interpretation and are consistent with it: viremia among adults on ART declined by approximately half, whereas resistance-associated viremia declined by four-fifths, consistent with national facility-based findings of high suppression on tenofovir/lamivudine/dolutegravir [18,19]. The more programmatically useful measure is resistance to the regimen in use. In 2016–2017, almost nine in ten adults failing with efavirenz or nevirapine detected in blood had resistance to that class, so failure usually meant the regimen had ceased to work; in 2022–2023, about one in twenty adults failing with dolutegravir had INSTI resistance. The decline in NRTI resistance is the more informative comparison, because the backbone was retained when NNRTIs were withdrawn: M184V declined from 21 of 38 to 5 of 61, and dual NNRTI and NRTI resistance fell from more than half of this stratum to 6.6%.

Unsuppressed virus on ART therefore carries a different meaning in the two rounds. In 2016–2017 it usually indicated that the regimen had failed, because resistance had accumulated under NNRTI pressure in the absence of routine VL monitoring; in 2022–2023 it indicates a regimen that remains active but is not being taken consistently. The adherence data support this reading, chiefly through what they fail to explain: reported adherence was no better in 2022–2023, and adjusting for it left the decline intact. Among adults who reported missing no days of treatment, three quarters carried NNRTI resistance and three quarters had drug detected in 2016–2017, whereas in 2022–2023 half had no resistance to any class tested and fewer than half had drug detected, suggesting that the self-report is the component that does not hold [20]. Two qualifications apply. The adults on ART in the two rounds were not the same population and treatment durations may differ, although resistance remained uncommon among those treated longer in 2022–2023.

Expressed as a proportion, NNRTI resistance among untreated adults rose from 12.7% to 22.0%, but the estimated number carrying it fell from 75,000 to 57,000, because the number of unsuppressed untreated adults fell from 588,000 to 258,000. The rising percentage therefore reflects resistant infections remaining in a shrinking untreated pool, not an increase in their number, and the same arithmetic was reported during treatment scale-up in Uganda [12]. That this resistance should persist among people not taking antiretrovirals has three likely explanations. Most of it was probably transmitted rather than selected within the person carrying it, since in 2016–2017 almost three quarters of adults failing NNRTI-based ART carried NNRTI-resistant virus, and pre-treatment NNRTI resistance had already been rising across the region before the transition [21]. Second, NNRTI mutations persist without drug pressure whereas most NRTI mutations do not: K103N carries little fitness cost and persists for years, whereas M184V impairs replication and reverts once the drug is withdrawn [22], a contrast our data show directly. Pooled pre-treatment NNRTI resistance across Eastern Africa reached 9.4% by 2022 [23], and about one in five recent infections in Tanzania carried NNRTI resistance in both surveys, well above the WHO 10% threshold [3].

Any integrase mutation at 9.9%, and 4.8% excluding non-B polymorphisms, is close to figures reported among people on dolutegravir in Ugandan national surveys, 8.6% in 2022 and 10.5% in 2023 [24,25], although those surveys used remnant samples from treated patients only. A clinic-based study in Dar es Salaam found major dolutegravir mutations in three of 30 unsuppressed adults on ART for at least a year [9], whereas we found none among adults on ART, although those studies sampled clinic attendees at defined treatment durations and are not directly comparable. Most mutations in our data were accessory or polymorphic, which have little effect alone but lower the barrier to high-level resistance in combination [26]. The observation of R263K and N155H together in a single recent infection, in an adult with no ARVs detected in blood, is consistent with transmitted resistance, although it rests on one participant.

Strengths of this analysis include the use of the only two national population-based drug resistance datasets available for Tanzania, and laboratory measures of recency and drug levels that allow each participant to be assigned to a comparable stratum rather than relying on self-report alone. Rebuilding the 2016–2017 weights using the approach used for the official 2022– 2023 weights enables comparison of national estimates rather than of samples.

Several limitations apply. The two rounds differed in methods and aims, were six years apart, and Tanzania also expanded test-and-treat and VL monitoring over this period, so some of the observed change may reflect these shifts in addition to the regimen. The rebuilt 2016–2017 weights assume that, within each region, the long-term infections selected for genotyping resembled those that were not; selection was unrelated to self-reported ART, drug detection, sex, age and VL, although selection on unrecorded characteristics cannot be excluded. The rounds used different laboratories and mutation panels, and sequencing succeeded less often in 2022– 2023 than in 2016–2017 (79.1% vs 94.1%), which could bias estimates if failure were associated with resistance. Some strata were small: recent infections numbered 31 and 19, and only 38 adults were on ART in 2016–2017, so the trend in transmitted resistance remains uncertain. Adherence was self-reported and is known to be over-reported, although this bias runs against our conclusion. Finally, resistance was defined as carrying any listed mutation rather than by Stanford HIVdb level, so polymorphic mutations such as E138A may overstate clinically important NNRTI resistance.

## Conclusions

Between 2016–2017 and 2022–2023, viral suppression among adults on ART rose from 87.0% to 94.3%. Among adults on ART who remained unsuppressed, NNRTI resistance fell from 72.7% to 31.1%, and NNRTI-resistant viremia fell from 9.4 to 1.8 per 100 adults on ART. Overall NNRTI resistance among unsuppressed adults did not change, because it rose among adults not on treatment, from 12.7% to 22.0%. Integrase inhibitor resistance is now present in 9.9% of unsuppressed adults, and 4.8% carry non-polymorphic mutations, so THIS 2022–2023 provides the population baseline for monitoring dolutegravir resistance. These findings support keeping NNRTIs out of first-line and prevention regimens, and including integrase genotyping in future pre-treatment and acquired resistance surveys. Because resistance is increasingly concentrated among adults not on treatment, closing the diagnosis and treatment gap is the most direct route to reducing the remaining burden.

## Data Availability

This is a secondary analysis of two existing datasets: the Tanzania HIV Impact Survey 2016-2017 and 2022-2023 (drug resistance, adult biomarker and adult interview files), produced by the National Bureau of Statistics (NBS), Tanzania, and the Office of the Chief Government Statistician, Zanzibar. The data are confidential individual-level records containing HIV serostatus, viral load, antiretroviral drug detection and viral genotype, are the property of the Government of Tanzania, and are released only under a signed data use agreement, so they cannot be deposited publicly or redistributed by the authors. They are available to any researcher on application to the custodian, NBS, which is independent of the author group: THIS 2022-2023 through the Tanzania National Data Archive (reference TZA-NBS-THIS-2022-2023-v01, https://microdata.nbs.go.tz), and THIS 2016-2017 by written application to the Statistician General, National Bureau of Statistics, Tanzania. The authors obtained the data through this process and had no special access privileges.

## Acknowledgments

We thank the participants and field teams of both THIS rounds, and the Government of Tanzania through the National Bureau of Statistics, the Office of the Chief Government Statistician (Zanzibar), the Tanzania Commission for AIDS, the Zanzibar AIDS Commission, the Ministry of Health, the National AIDS, STIs and Hepatitis Control Programme, the National Public Health Laboratory, the Zanzibar Ministry of Health, ICAP at Columbia University, and the U.S. Centers for Disease Control and Prevention. The findings and conclusions are those of the authors and do not necessarily represent the official position of the agencies that supported the surveys.

## Supporting information

**S1 Text. Supplementary methods and results.** Sensitivity and secondary analyses, the check on how participants were chosen for genotyping in 2016–2017, validation of the derived variables and the rebuilt weights, estimated numbers of adults carrying resistance, and the effect of recent ART initiation.

**S1 Table. Selection for genotyping among eligible long-term infections, THIS 2016–2017.** Selection rates and conditional logistic regression within region.

**S2 Table. Unweighted drug resistance by class and stratum, THIS 2016–2017 and 2022– 2023.** Counts, percentages and Fisher exact p values for each drug class within each stratum.

**S3 Table. Main adjusted odds ratios under alternative weighting approaches, THIS 2022– 2023 versus THIS 2016–2017.** Eight weight constructions, including unweighted and trimmed weights, each adjusted for sex and age group.

**S4 Table. Frequency of each mutation present on both panels, by survey, THIS 2016–2017 and THIS 2022–2023.** Unweighted counts and percentages for the 52 of the 75 shared PR/RT mutations that were observed at least once in either survey.

**S5 Table. INSTI mutations among adults with a successful integrase sequence, THIS 2022– 2023, by stratum.** Each mutation observed, its classification, and the number of adults carrying any, non-polymorphic, or major dolutegravir mutations.

**S6 Table. Estimated number of unsuppressed adults with INSTI mutations, by mutation basis and stratum, THIS 2022–2023.** Weighted national totals with confidence intervals alongside unweighted participant counts.

## Notes

### Competing Interest Statement

The authors have declared no competing interest.

### Author Declarations

Both parent surveys were approved by the institutional review boards of the U.S. Centers for Disease Control and Prevention (approval 7423), Columbia University Medical Center (AAAU2766 M01Y01), the Tanzania National Institute for Medical Research (NIMR/HQ/R.8a/Vol.1X/4125) and the Zanzibar Health Research Institute (ZAHREC/04/PR/SEPT/2022/29). The present study is a secondary analysis of de-identified data from those surveys and required no additional approval.

